# CPU-benchmarked deep learning for expert-defined myocardial perfusion classification from unreconstructed stress SPECT projections

**DOI:** 10.64898/2026.12.17.26370649

**Authors:** Fatemeh Kazemzadeh, Mohammadmehdi Kazemzadeh, Elham Ebrahimi, Mehrzad Lotfi, Farshid Gheisari

**Affiliations:** Shiraz University of Medical Sciences, Shiraz, Iran; Department of Engineering for Innovation, University of Salento, Lecce, Italy

**Keywords:** myocardial perfusion imaging, SPECT, deep learning, projection imaging, CPU inference, stress-first imaging

## Abstract

**Background:** Most deep-learning studies of myocardial perfusion SPECT have focused on reconstructed images and polar maps. We evaluated a compact image-only classifier operating directly on unreconstructed detector projections and assessed its model footprint and CPU processing performance.

**Methods:** This retrospective single-centre study included 2,123 patients who underwent a two-day supine technetium-99m stress/rest myocardial perfusion SPECT protocol. Patient-level reference labels were assigned by two experts following stress/rest polar-map review and confirmed by a cardiac nuclear medicine specialist. The primary classifier received stress projection data without requiring reconstructed volumes or polar maps. A separate matched-phase experiment compared stress-only, rest-only, and combined stress/rest inputs.

**Results:** The primary stress-projection classifier achieved areas under the receiver operating characteristic curve (AUCs) of 0.913 (95% confidence interval [CI], 0.871–0.948; n = 198) in the internal test cohort and 0.970 (95% CI, 0.958–0.981; n = 809) in the same-centre held-out cohort. In the separate matched-phase experiment involving 793 held-out patients, AUCs were 0.895 for stress-only, 0.910 for rest-only, and 0.940 for combined inputs. Combined inputs significantly outperformed stress-only inputs (AUC difference, 0.045; 95% CI, 0.030–0.060; adjusted P = 1.56 × 10^−8^). The primary model used two 64 × 64 half-arc mean channels, comprising 8,192 scalar values, and contained 27,665 parameters with a saved model size of approximately 140 KiB. Median CPU processing time was 3.3 ms per stress DICOM file (95th percentile, 3.8 ms) in the tested ARM64 configuration.

**Conclusions:** Direct inference from unreconstructed stress SPECT projections provides a compact alternative input pathway to reconstruction-dependent image analysis. The small model and measured millisecond CPU processing support further investigation of low-footprint stress-projection classification. Although stress-only inference was feasible, the matched-phase experiment showed additional discrimination from combined stress/rest inputs. These findings do not establish that rest imaging can be omitted or that radiation exposure can be reduced.

## 1. Introduction

Myocardial perfusion single-photon emission computed tomography (SPECT) analysis commonly proceeds from detector projections to reconstructed images, myocardial extraction, polar maps, and quantitative comparison with normal limits[1]. Dedicated software, including Cedars-Sinai quantitative perfusion tools, supports parts of this reconstruction-based workflow[2]. Deep-learning studies have generally evaluated reconstructed images or polar maps[3–9], including angiography-linked and clinically deployed systems[10–13], physician assistance, and prognostic prediction[14–16]. Publicly described myocardial perfusion datasets and automated myocardial-wall identification studies further illustrate the expanding role of computational image analysis in this field[17, 18]. These approaches use established clinical representations, but generally require intermediate image-processing steps before quantitative assessment.

Stress-first and stress-only myocardial perfusion strategies have been studied as ways to avoid a rest acquisition in selected patients when stress findings and the clinical context support that decision[19–25]. Avoiding a rest acquisition may reduce additional radiotracer exposure and the associated radiation burden; however, patient selection must be clinically validated and cannot be inferred from image classification performance alone. A classifier that operates on stress projections could potentially provide an early, low-footprint signal within such a pathway, but its ability to support decisions about omitting rest imaging requires separate evaluation.

Detector projections have also been used for task-based acquisition evaluation and optimization[26–30] and for learning-based synthesis, correction, denoising, or reconstruction[31–39]. Direct classification from projections has been explored in other SPECT applications, and recent work has examined tracer-aware classification in stress-rest myocardial perfusion imaging[40, 41]. The opportunity examined here is different: using detector-domain data for an initial patient-level classification without generating a reconstructed volume or polar map as part of model inference.

This distinction may be relevant where hardware, storage, or dedicated software availability is constrained. Our primary model reduces the 32-view acquisition to two half-arc mean channels, each retaining the native 64 × 64 detector matrix, and uses a small two-dimensional convolutional classifier. We report the saved model size, source DICOM file size, and a defined CPU processing-time benchmark. We also compare matched stress-only, rest-only, and combined-phase models to quantify the incremental classification information associated with including the rest phase. These measurements characterize this implementation; they do not establish lower end-to-end storage, memory use, or processing time than QPS or another polar-map workflow, because those systems were not benchmarked directly.

## 2. Materials and methods

### 2.1. Study design, cohort, and reference standard

This retrospective single-centre cohort study used examinations from Al-Zahra Cardiology Hospital, Shiraz, Iran. All patients underwent the same two-day supine technetium-99m stress/rest myocardial perfusion SPECT protocol. Source DICOM nuclear-medicine projection acquisitions of the heart and adjacent thoracoabdominal structures contained 32 angular views of 64 × 64 pixels; available internal headers specified a 180° rotation with 5.625° angular increments. Of 1,649 held-out source files, 125 retained the relevant acquisition fields and 1,524 lacked them. The metadata and frame topology support describing the input as rotational myocardial perfusion SPECT projections. The exact recruitment/acquisition date range, scanner vendor and model, detector details, and administered activities were not retained. Exported dates had been harmonized and therefore could not establish the original study period.

Two experts assigned patient-level normal/abnormal reference labels after reviewing the stress and rest examinations, including reconstructed polar maps; a specialist in cardiac nuclear medicine confirmed all interpretations. These expert-defined labels were the binary reference in all experiments, including stress-only input experiments. The primary projection classifiers received unreconstructed stress DICOM projections, not the polar maps used to establish the reference labels. Detailed perfusion scoring criteria, reader blinding, disagreement resolution, and handling of equivocal cases were not available in the retained records. No age, sex, or other demographic or clinical variables were supplied to the classifiers; model inputs were image-derived data only.

Source files included 1,372 stress and 1,371 rest records internally, and 832 stress and 817 rest records in the held-out folder. The source folders contained 1,318 internal and 810 held-out filename-derived identifiers. The prepared primary stress benchmark contained 1,314 internal patients (919 training, 197 validation, and 198 internal-test) and 809 same-centre held-out patients. Both phases were available as candidate matches for 1,314 internal and 808 held-out benchmark patients, but all 14 primary classifier configurations selected stress records and did not require a rest pair. The additional paired-phase experiment used a separate matched subset. The available manifests do not preserve a record-level explanation for all source-to-benchmark count differences, including the one-identifier difference in the held-out cohort. Patient identifiers were derived from source filenames; label conflicts were quarantined, and four internal records from two identifiers were excluded under the overlap rule. Preparation screened for cross-partition duplicates using available identifiers and SHA-256 hashes of decoded model-source arrays. After filtering, no filename-derived patient identifier or array hash was shared across the internal and held-out manifests. The frozen DICOM manifests also shared no nonempty exported PatientID, StudyInstanceUID, or SeriesInstanceUID. One exported InstitutionName value occurred in both cohorts, consistent with the clinical confirmation of a shared source hospital. These checks establish separation under the recorded identifiers but cannot exclude aliases introduced during export. Internal records were grouped and split by patient using label-stratified 70:15:15 partitions (seed 42). The source folders named ee and eee supplied the held-out records. Scores from multiple eligible scans of one patient were averaged before patient-level evaluation. The held-out cohort came from the same hospital and is not external validation.

### 2.2. Projection inputs and preprocessing

DICOM rescale slope and intercept were applied where available. Linear interpolation was used where required to obtain 32 × 64 × 64 arrays, followed by clipping at the first and 99th percentiles and whole-stack z-score standardization using each acquisition’s own clipped mean and standard deviation (minimum denominator, 10^−6^). Each acquisition was normalized independently; paired stress and rest phases were normalized separately, and no cross-patient intensity statistics were used. The primary two-channel input averaged views 1– 16 and 17–32 separately, retaining the two half-arc means as channels. This produced 8,192 scalar image values (2 × 64 × 64), compared with 131,072 values in the original 32-view stack; this is a comparison of input dimensionality, not a direct measurement of peak memory. For tiled inputs, the 32 views were arranged in acquisition order in a 6 × 6 grid with four zero tiles, yielding a 384 × 384 image. Per-view models shared weights across individual views, the native-stack model received the ordered stack, and supplied 64^3^ reconstructed arrays were resampled to 32 × 64 × 64 and standardized using the same intensity procedure. The primary classifier operated on unreconstructed stress projections and did not receive reconstructed volumes or polar maps.

A specialist created and quality-reviewed ground-truth binary foreground masks for 157 projection series (81 stress and 76 rest), each containing 32 angular views, for 5,024 annotated views in total. The frozen primary segmentation manifest included 80 eligible stress series, with 56 training, 16 validation, and eight test patients. A 2D U-Net adapted from the original architecture used skip connections at widths 16, 32, and 64, a width-128 bottleneck, and sigmoid output; training combined binary cross-entropy and one minus the soft Dice score against supplied masks[42]. Whole-stack Dice, intersection over union, and background-inclusive pixel accuracy were calculated at a probability threshold of 0.5. For each detector view with two nonempty foregrounds, HD95 was the larger of the two directed 95th-percentile Euclidean boundary distances in detector pixels, averaged over eligible views within patients and then over patients; one-empty and both-empty views were counted separately. In a separate 3D segmentation pathway, the clinical team reported that binary projection masks were reconstructed using the same workflow as the DICOM projections and stored as float32 volumes; the segmentation loader binarized these volumes at an intensity threshold of 0.04. No fitted 3D segmentation checkpoint or clinical 3D reference was available. For classification ablations, predicted probability masks were generated independently for each detector view. The original hard mask was the pixelwise region with predicted probability ≥0.5, without dilation or bounding-box cropping. The original soft mask Gaussian-smoothed sigmoid probabilities with standard deviations (0, 1, 1) over the angular and two detector axes, without dilation or temperature scaling. Masks multiplied standardized inputs before averaging or tiling. Gated attention classifiers used unmasked views and learned weights over view features; their softmax was a separate operation without an explicit temperature parameter.

### 2.3. Reconstructed-volume comparator

For the separate volume-based comparison, the 32 angular projection views (each 64 × 64 pixels) were reconstructed into a 64 × 64 × 64 voxel volume using the archived ASTRA workflow. The reconstruction script specifies SIRT3D_CUDA with 200 iterations, parallel-beam geometry, unit detector spacing in both directions, and a 64^3^ output grid. It defines 32 angles as 225° − j × 5.625° for j = 0,…,31 and transposes the decoded projection array into detector-row, angle, and detector-column order. No intensity normalization or post-smoothing was applied, and attenuation and scatter corrections were not configured in the script. This is a computational reconstruction from projection data, not a separately acquired volumetric scan. No per-series run log links these exact settings to every supplied array used for classification, and the ASTRA version was not retained. The reconstructed-volume classifier was a separate comparator; reconstruction was not part of the primary two-channel classifier pathway.

### 2.4. Model architectures and training

The 2D encoder used three convolutional blocks with widths 16, 32, and 64; each block comprised a same-padded 3 × 3 convolution, rectified linear activation, and 2 × 2 max pooling. Global spatial average pooling produced a 64-component feature vector. Aggregation strategies comprised per-view probability averaging with a shared sigmoid head, mean-feature averaging, gated attention, and ordered 2.5D learning. The gated-attention model encoded each view independently and learned weights over the resulting feature vectors using parallel 64-unit tanh and sigmoid projections, elementwise multiplication, a scalar projection, and softmax over views[43]. The ordered 2.5D model encoded each view with its immediate neighbours as three channels, replicated boundary views, added learned position embeddings, applied a bidirectional gated recurrent unit with 32 units per direction, and pooled the sequence with gated attention. Native-stack and supplied-volume 3D networks used widths 8, 16, and 32 with same-padded 3 × 3 × 3 convolutions and 2 × 2 × 2 max pooling, followed by global pooling; they were fitted separately. Except for per-view probability averaging, classifiers used a 64-unit rectified-linear dense layer, dropout of 0.4, and sigmoid output. TensorFlow classifiers used binary cross-entropy and Adam (initial learning rate 3 × 10^−4^), batch size four, and at most 100 epochs. The validation-loss schedule halved the learning rate after four plateau epochs down to 10^−6^. Training batches used an intensity multiplier sampled uniformly from 0.9 to 1.1 and additive Gaussian noise with standard deviation 0.02. Early stopping used 12 epochs of patience and restored weights at minimum validation loss. Models and weights were stored in HDF5 format.

### 2.5. Matched-phase and mask-radius refit experiments

For the matched-phase experiment, one stress and one rest record were paired by filename-derived patient identifier within each source and label folder, retaining unique phase candidates with the stress record present in the frozen benchmark. Duplicate decoded-image hashes were screened across partitions. Pairing did not use exported StudyDate, and a clinical examination crosswalk was unavailable. The stress and rest models each received two half-scan mean channels; the combined model concatenated the two stress and two rest channels and used the same convolution widths and classifier head. All three models used the same patients and their own internal-validation Youden thresholds. For the mask-radius experiment, the two-channel stress model was refitted with an unmasked baseline and hard masks dilated by disk radii of 0, 2, 4, or 8 detector pixels. Dilation was applied independently in each view after thresholding and before intensity multiplication; the preferred radius was selected by validation ROC area among the masked configurations. The phase and radius refits used seed 42, batch size 32, at most 30 epochs, Adam at 3 × 10^−4^, no intensity augmentation, learning-rate scheduling after three plateau epochs (minimum 10^−6^), and early-stopping patience of seven epochs.

### 2.6. Statistical analysis

Patient-level ROC area, average precision, and confusion-derived metrics were calculated. Original model-specific cutoffs maximized the Youden index on internal validation and were applied unchanged to both test cohorts. Original ROC intervals were percentile intervals from 1,000 patient bootstrap samples. Paired ROC differences used 2,000 label-stratified shared bootstrap resamples. Two-sided correlated DeLong tests[44] and exact McNemar tests were performed, with separate Holm corrections[45]. The original comparison family comprised ten model contrasts in each of two test cohorts (20 contrasts in total); the matched reconstruction comparison comprised three contrasts. Holm adjustment for the revision experiments was performed separately by test type and experiment across both test cohorts; the phase experiment comprised six contrasts across cohorts, and the mask-dilation family comprised 14 contrasts. Difference intervals were pointwise and conditional on fitted models. Reconstruction-availability analyses used 2,000 within-stratum patient bootstrap draws stratified by label (seed 42), and concordance across availability groups assigned ties half weight.

Segmentation metrics included whole-stack Dice, intersection over union, background-inclusive pixel accuracy, and view-level HD95; views with empty masks were tabulated separately. Calibration was assessed using Brier scores and five approximately equal-count groups, with pointwise Wilson intervals for the two-channel model; no recalibration was applied. The exploratory ≥95%-sensitivity operating point was selected after inspection of held-out results, then fitted using validation predictions alone by selecting the retained finite validation ROC point with the lowest false-positive rate among points with sensitivity ≥95%. Therefore, it was not a prespecified operating point. Grad-CAM targeted the predicted class after checking the classifier forward path[46]. Feature embeddings were standardized for visualization; UMAP used 15 neighbours and minimum distance 0.1, and t-SNE used perplexity 30 with random initialization. Both methods are established visualization approaches[47, 48]. Both embeddings used seed 42; labels were used only to colour points, and coordinates were fitted independently for each input phase.

### 2.7. Grad-CAM and feature-space visualization

Positive-evidence Grad-CAM for the predicted class was computed from the last convolutional feature map[46]. The attribution forward path was checked against the original classifier before export, and exported probabilities were checked against saved patient scores within 10^−4^. Illustrative examples were restricted to single-scan patients. The main review display used an existing seed-42 outcome-stratified sample, with one case per outcome for each model in Figure 5; Figure 7 shows the available three correct-normal and three correct-abnormal two-channel cases from that sample. For the two-channel classifier, one shared spatial attribution map was applied to both half-arc mean inputs. For the native-stack model, fixed angular views 11 and 22 were displayed. For each phase model, the 64-unit penultimate feature vector was extracted for each of the 793 matched held-out patients and standardized before visualization. UMAP and t-SNE were fitted separately for stress, rest, and combined inputs; labels were used only for plotting colours. Because each embedding has independently fitted coordinates and arbitrary axes, these plots were treated as descriptive visualizations rather than quantitative performance measures.

### 2.8. CPU processing-time benchmark

Serial wall-clock processing time was measured for 100 stress DICOM files sampled with seed 42 from held-out scan records. The two-channel classifier ran with TensorFlow 2.13.0 on an ARM64 Mac CPU using four intra-operation threads after ten warm-up passes. Timing included file reading, DICOM decoding, rescaling, normalization, view averaging, and one forward pass; it excluded model loading, network transfer, and clinical-system integration, and file reads may have been served from cache. The classifier contained 27,665 parameters and its saved model occupied approximately 140 KiB; the median source stress DICOM file size was 259 KiB. These are per-file/model file sizes and do not describe storage required for a complete patient examination. The exact CPU model, operating-system release, Python version, remaining library versions, and ASTRA version were not preserved. No direct QPS or polar-map workflow runtime, peak-memory, or storage comparison was performed.

## 3. Results

### 3.1. Cohort assembly and primary classification

The source folders contained 4,392 stress/rest DICOM files associated with 1,318 internal and 810 held-out filename-derived identifiers. The prepared primary stress benchmark contained 2,123 patients: 919 training, 197 validation, 198 internal-test, and 809 same-centre held-out patients. The internal- and held-out-test cohorts included 80/198 and 384/809 abnormal patients, respectively. Source-folder and prepared-benchmark counts describe different processing stages; the available manifests do not account for every difference between those counts. Fourteen classifiers compared projection, masking, and supplied-volume configurations (Figures 1 and 2).

**Figure 1.**
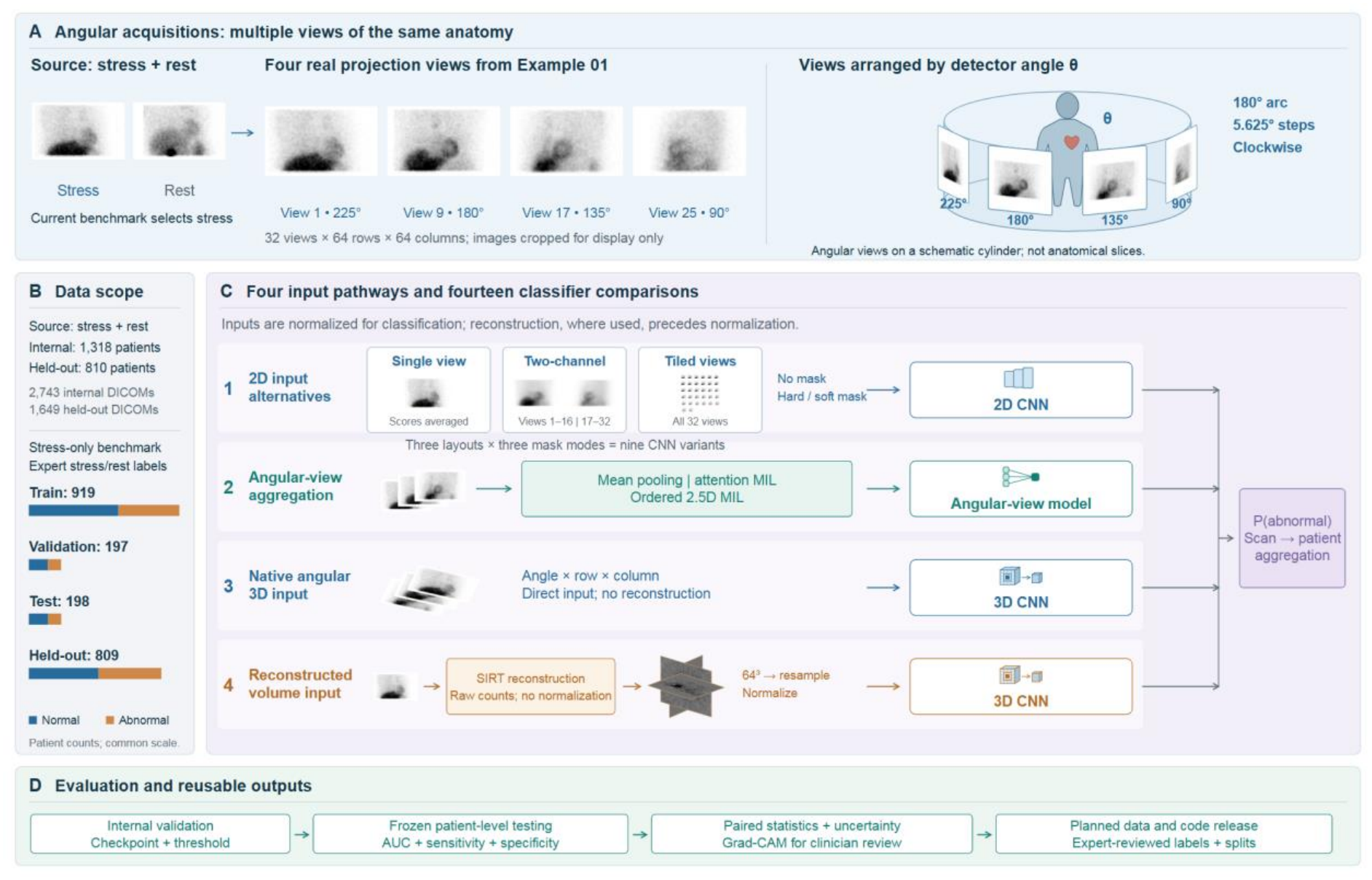
Source data and projection pathways. (A) Example supine stress/rest examination and four stress projection views from different detector angles. (B) Source-folder identifiers and prepared benchmark cohorts; these counts refer to different processing stages and are not interchangeable. (C) Input representations and classifiers. (D) Evaluation workflow and planned data and code release. The primary benchmark uses stress projection inputs; expert reference labels were derived from stress/rest polar-map review.

**Figure 2.**
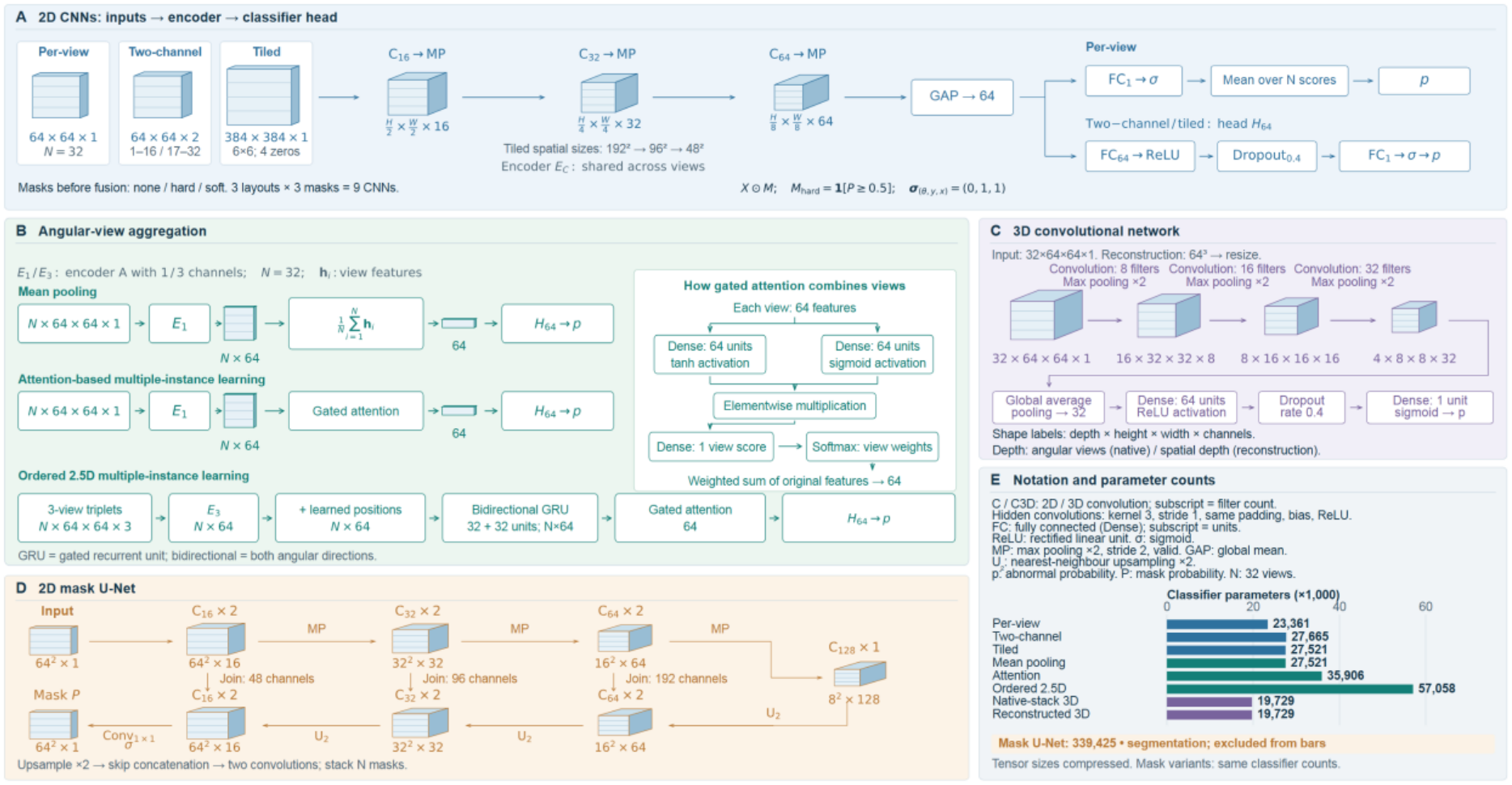
Model architectures. Implemented 2D, view-aggregation, 3D, and mask networks with input shapes, tensor transformations, and parameter counts. Tensor blocks encode relative dimensions on a compressed scale. The native-stack and reconstructed-volume models share the same architecture and were fitted separately.

The unmasked two-channel classifier led validation (ROC area, 0.906). ROC areas were 0.913 (95% confidence interval, 0.871–0.948) internally and 0.970 (0.958–0.981) in the same-centre held-out cohort. At the validation-selected cutoff of 0.416, internal sensitivity/specificity were 78.8%/83.1%, and held-out sensitivity/specificity were 92.7%/88.0% (356/384 abnormal and 374/425 normal patients correctly classified). Held-out accuracy was 90.2%.

The native-stack ROC area was 0.961. The two-channel advantage was 0.0085 (adjusted DeLong P = 0.0572), versus 0.0263 over ordered 2.5D learning (P = 3.4 × 10^-5). At their selected cutoffs, two-channel predictions correctly classified 35 patients missed by native-stack predictions, versus 14 in the reverse direction (adjusted McNemar P = 0.0380; Figure 3).

**Figure 3.**
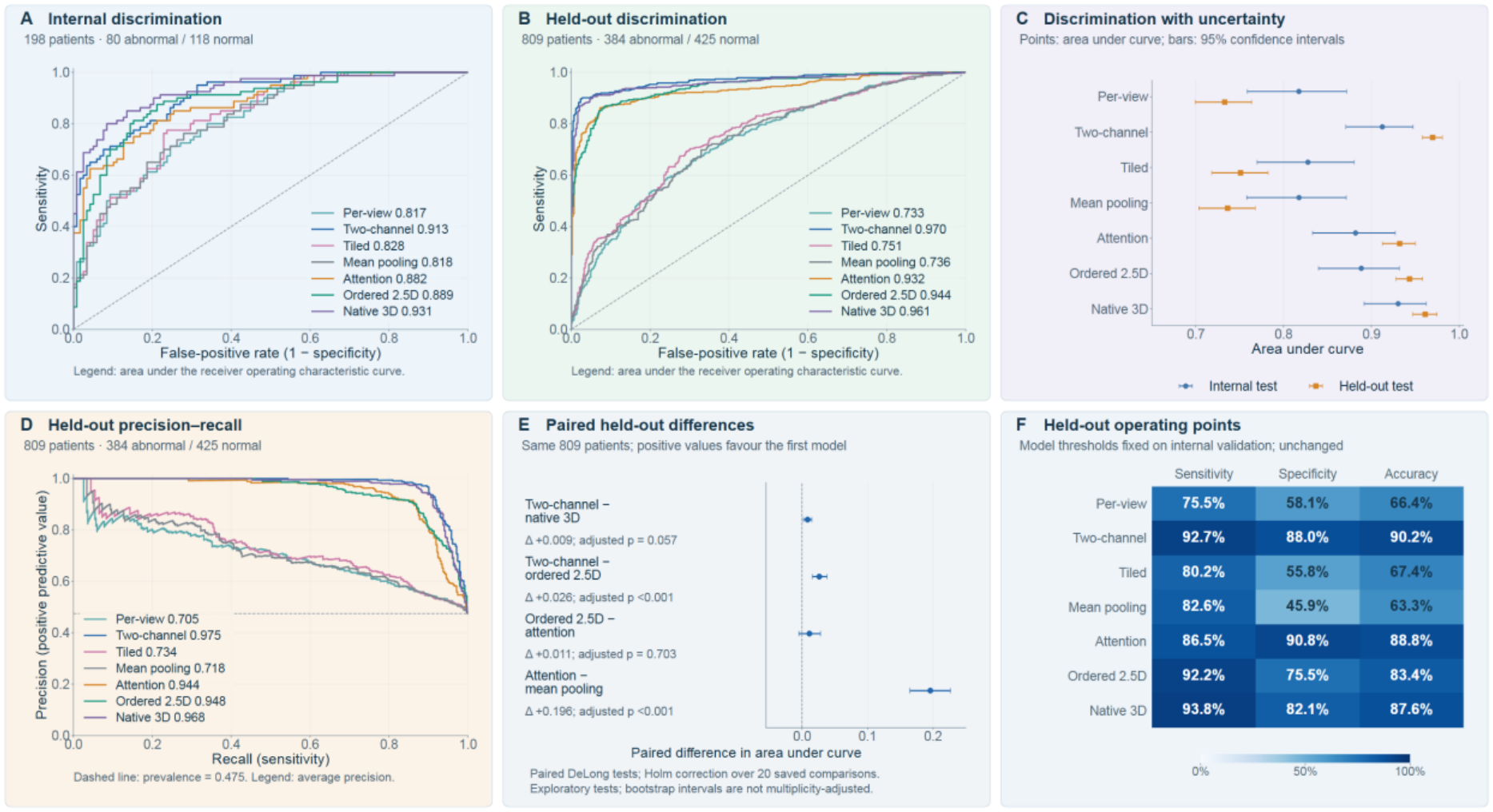
Patient-level classification with unmasked projection inputs. (A, B) Internal-test (n = 198) and held-out (n = 809) receiver operating characteristic curves. (C) ROC areas with pointwise 95% bootstrap confidence intervals. (D) Held-out precision-recall curves; the dashed line shows abnormal prevalence. (E) Selected paired ROC-area differences with pointwise 95% intervals and Holm-adjusted DeLong tests. (F) Thresholded held-out metrics at validation-selected cutoffs.

### 3.2. Masking and reconstructed-volume comparisons

The eight-patient segmentation test yielded Dice 0.789, intersection over union 0.655, pixel accuracy 99.0%, and mean HD95 2.76 pixels. HD95 was defined for 250/256 views; six had foreground in only one mask. Predicted masks were generated for all 2,129 projection records. Across three classifier layouts, masking reduced held-out ROC area by 0.076–0.286 (all adjusted DeLong P < 0.001).

In exploratory two-channel refits, held-out ROC areas were 0.614/0.607/0.525/0.570 at radii 0/2/4/8 pixels, versus 0.905 unmasked. Validation selected radius zero. Its difference from unmasked was −0.291 (95% confidence interval, −0.330 to −0.256). Foreground coverage increased from 2.1% to 13.3% across tested radii.

Among the 699 patients with supplied reconstructions, ROC areas were 0.991 for the two-channel projection model, 0.986 for the native-stack projection model, and 0.942 for the supplied-volume model. Two-channel minus supplied-volume was 0.0492 (95% confidence interval, 0.0348–0.0656; adjusted P = 2.14 × 10^-9). Native-stack minus supplied-volume was 0.0438 (0.0303–0.0593; P = 1.68 × 10^-8), and two-channel minus native-stack was 0.0054 (0.0002–0.0105; P = 0.0391; Figure 4).

**Figure 4.**
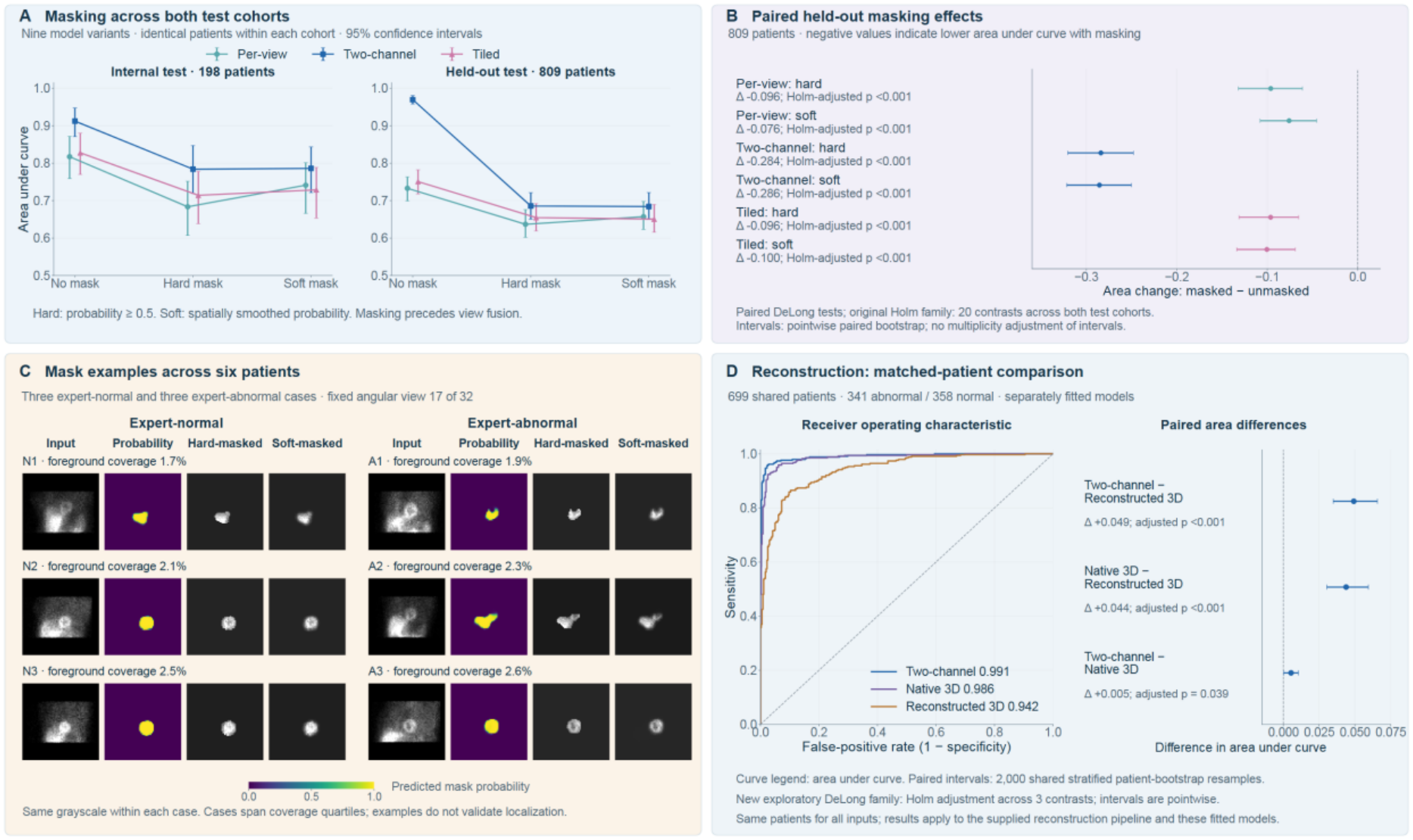
Masking and representation comparisons. (A) ROC areas and pointwise 95% bootstrap confidence intervals across masks and representations. (B) Paired masked-minus-unmasked ROC-area differences with pointwise 95% intervals and Holm-adjusted DeLong tests. (C) Six held-out examples at within-label quartiles of mask coverage, independent of classifier score, shown at angular view 17. (D) ROC curves and paired differences for three models on the same 699 patients. The paired tests in (D) use a separate Holm family of three.

**Figure 5.**
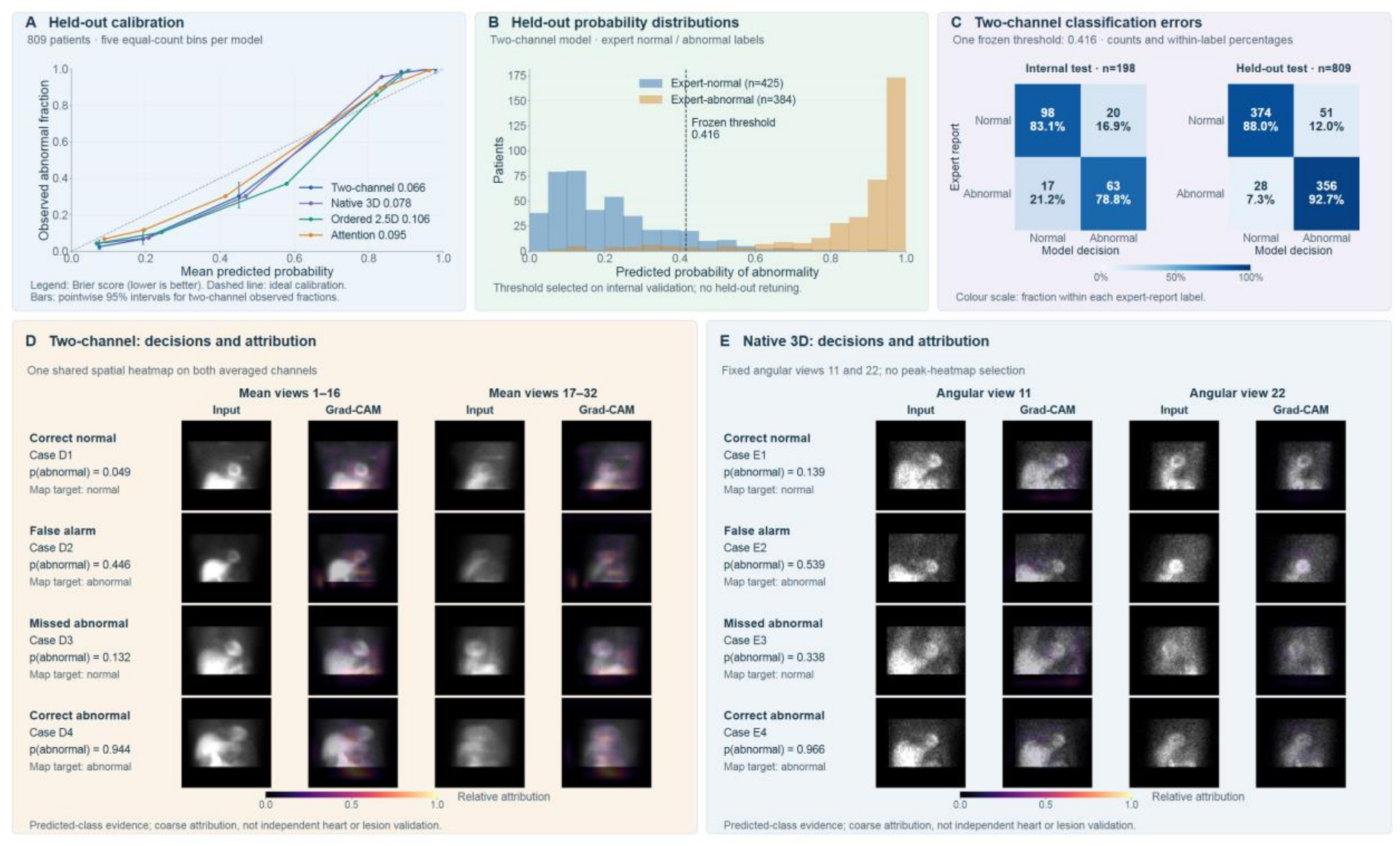
Calibration, decisions, and attribution. (A) Five-bin held-out calibration for four models, with pointwise Wilson intervals for the two-channel model. (B) Two-channel probability distributions and original threshold. (C) Internal-test and held-out confusion matrices. (D, E) Correct-normal, false-positive, false-negative, and correct-abnormal examples for the two-channel and native-stack models, respectively. The two-channel map is shared across both inputs. Native-stack panels show angular views 11 and 22. Colour represents relative positive attribution to the predicted class.

The export contained no reconstruction for 110 patients (43 abnormal and 67 normal). Their two-channel ROC area was 0.807 (95% confidence interval, 0.718–0.887). Missing-volume patients were therefore harder to rank than the reconstruction-available group. The reason for missing exports was unknown.

### 3.3. Calibration, thresholds, and attribution

Held-out Brier scores were 0.066, 0.078, 0.106, and 0.095 for the two-channel, native-stack, ordered-2.5D, and attention models, respectively (Figure 5). At the original validation-selected cutoff of 0.416, held-out sensitivity and specificity were 92.7% and 88.0%. In an exploratory analysis, a higher-sensitivity cutoff of 0.138 was selected after inspection of held-out results but estimated from validation predictions; it increased held-out sensitivity to 98.2% while specificity fell to 42.8%. This operating point was not prespecified and is not evidence of clinical triage safety. Across the four models, 14 abnormal patients were jointly missed and 16 normal patients were jointly flagged at the original cutoffs (Figure 6). Grad-CAM examples included correct classifications and errors, and attribution sometimes extended beyond the expected myocardial field (Figures 5 and 7).

**Figure 6.**
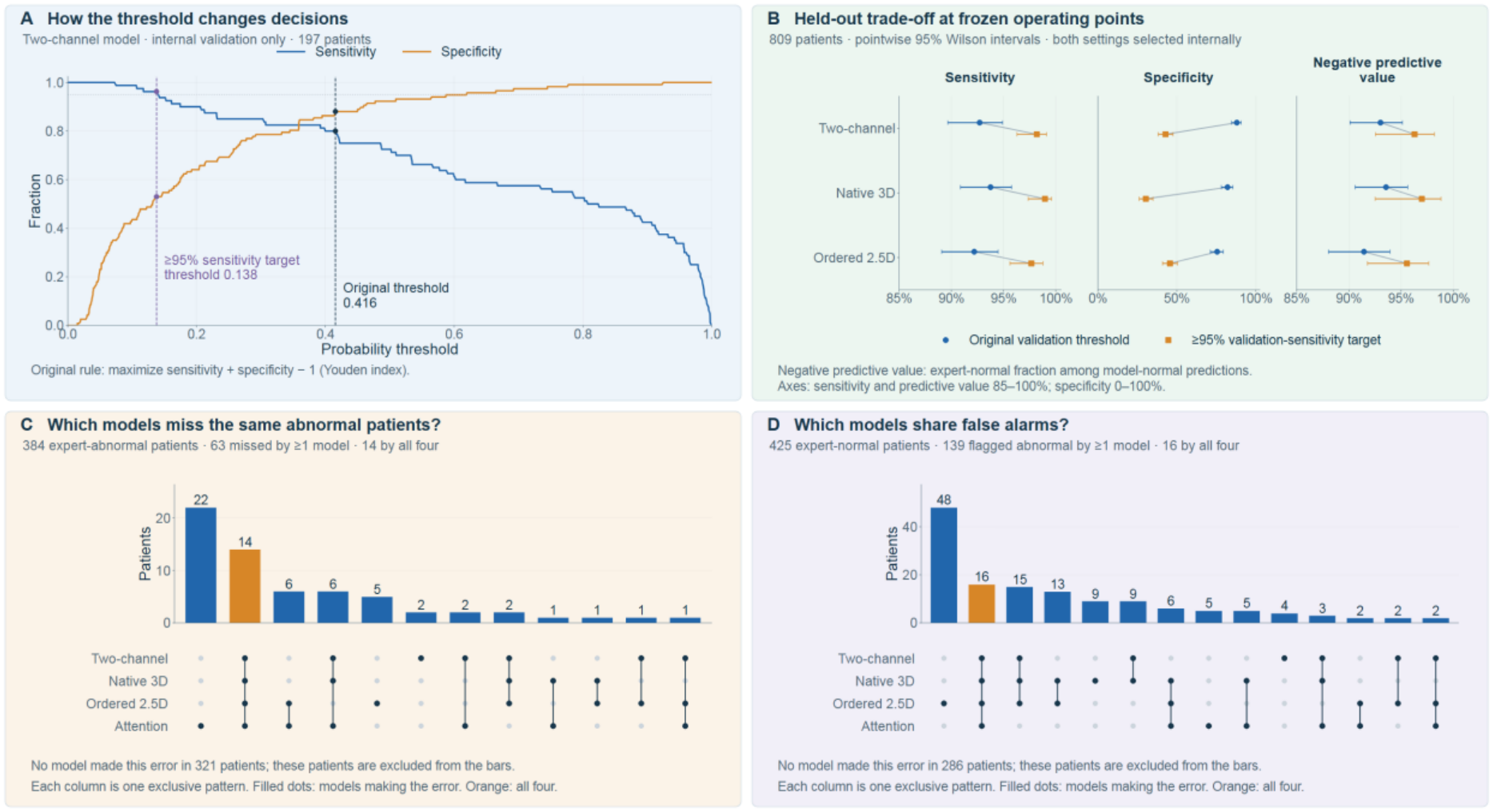
Exploratory operating points and shared classification errors. (A) Two-channel validation sensitivity and specificity at the original and exploratory higher-sensitivity cutoffs. The sensitivity target was selected after inspection of held-out results and the cutoff was fitted using validation predictions only. (B) Held-out metrics with pointwise 95% Wilson intervals at the original and higher-sensitivity settings. (C, D) Exclusive intersections of missed abnormal cases and false alarms at the original cutoffs; orange identifies errors shared by all four models.

**Figure 7.**
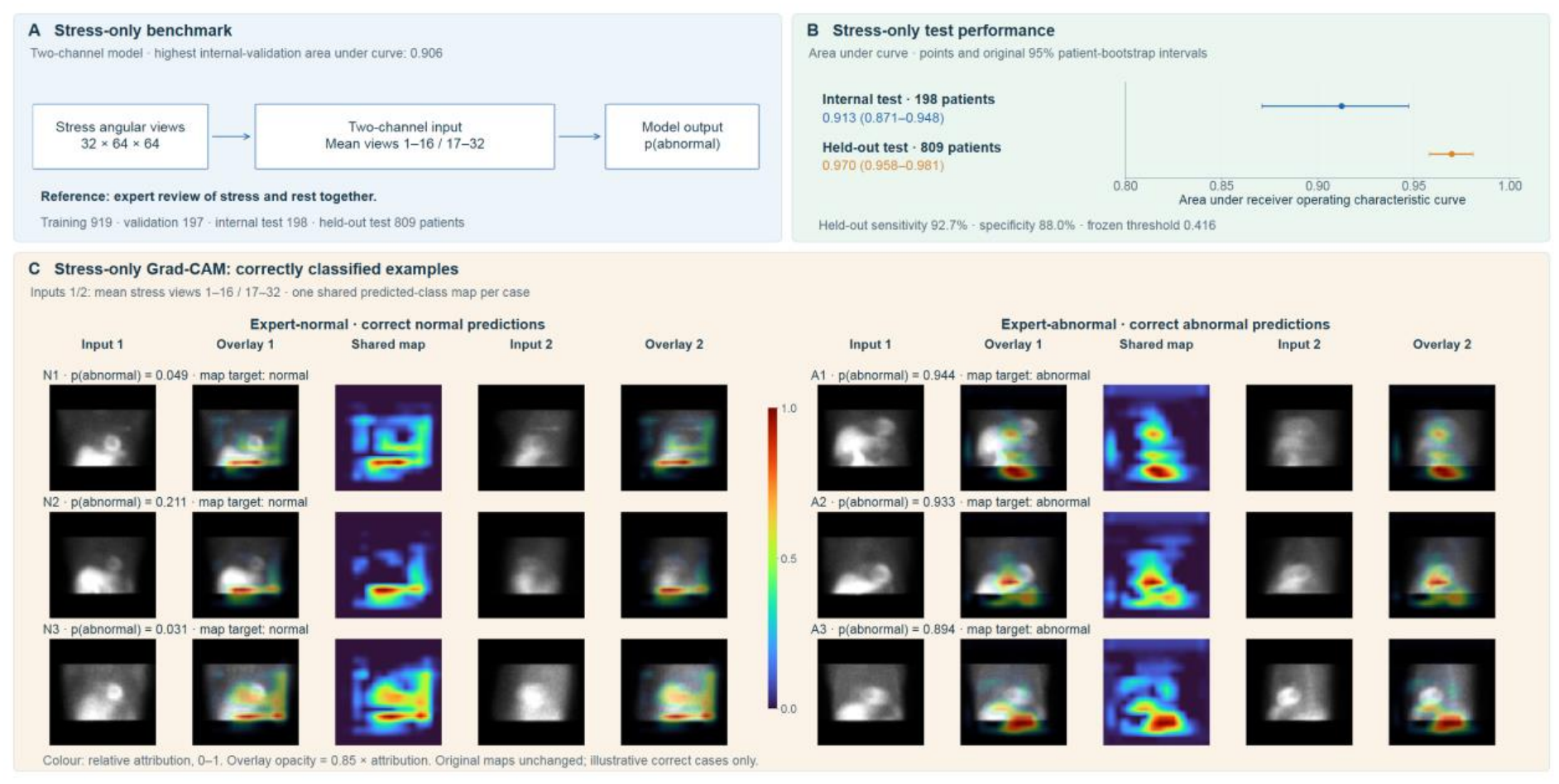
Stress-projection classification pathway and representative correctly classified cases. (A) Two-channel stress input and benchmark scope. (B) Internal-test and same-centre held-out performance. (C) Three correct-normal and three correct-abnormal cases from the existing review sample. The same attribution map is applied to both half-scan means. Colour and opacity emphasize higher relative attribution while preserving the original relative map values.

To complement cohort-level metrics, Figure 7 shows the primary stress-only input pathway and six illustrative correctly classified examinations (three expert-normal and three expert-abnormal) selected from the existing review sample. These examples demonstrate the form of model output but, because they were selected as correct cases, do not estimate the frequency of errors or establish anatomical localization.

### 3.4. Matched stress/rest experiment: incremental value of rest input

The paired-phase experiment included 883 training, 188 validation, 190 internal-test, and 793 held-out patients. Held-out ROC areas were 0.895 for stress, 0.910 for rest, and 0.940 for combined inputs. Combined minus stress was 0.045 (95% confidence interval, 0.030–0.060; adjusted DeLong P = 1.56 × 10^−8^; McNemar P = 3.18 × 10^−8^), with 118 versus 44 uniquely correct decisions. Combined minus rest was 0.030 (0.018–0.042; adjusted DeLong P = 2.89 × 10^−6^; McNemar P = 0.00189). Stress versus rest ROC-area difference was unclear (DeLong P = 0.697), while thresholded accuracy favoured rest (McNemar P = 0.0155).

The internal combined-minus-stress difference was 0.009 (95% confidence interval, −0.023 to 0.042; adjusted P = 1.00). These comparisons concern matched refits with a different schedule from the primary benchmark. UMAP and t-SNE visualizations for the same 793 held-out patients are shown in Figure 8. The embeddings were independently fitted for each phase and are descriptive; their arbitrary axes do not support quantitative comparisons of cluster separation or model performance.

**Figure 8.**
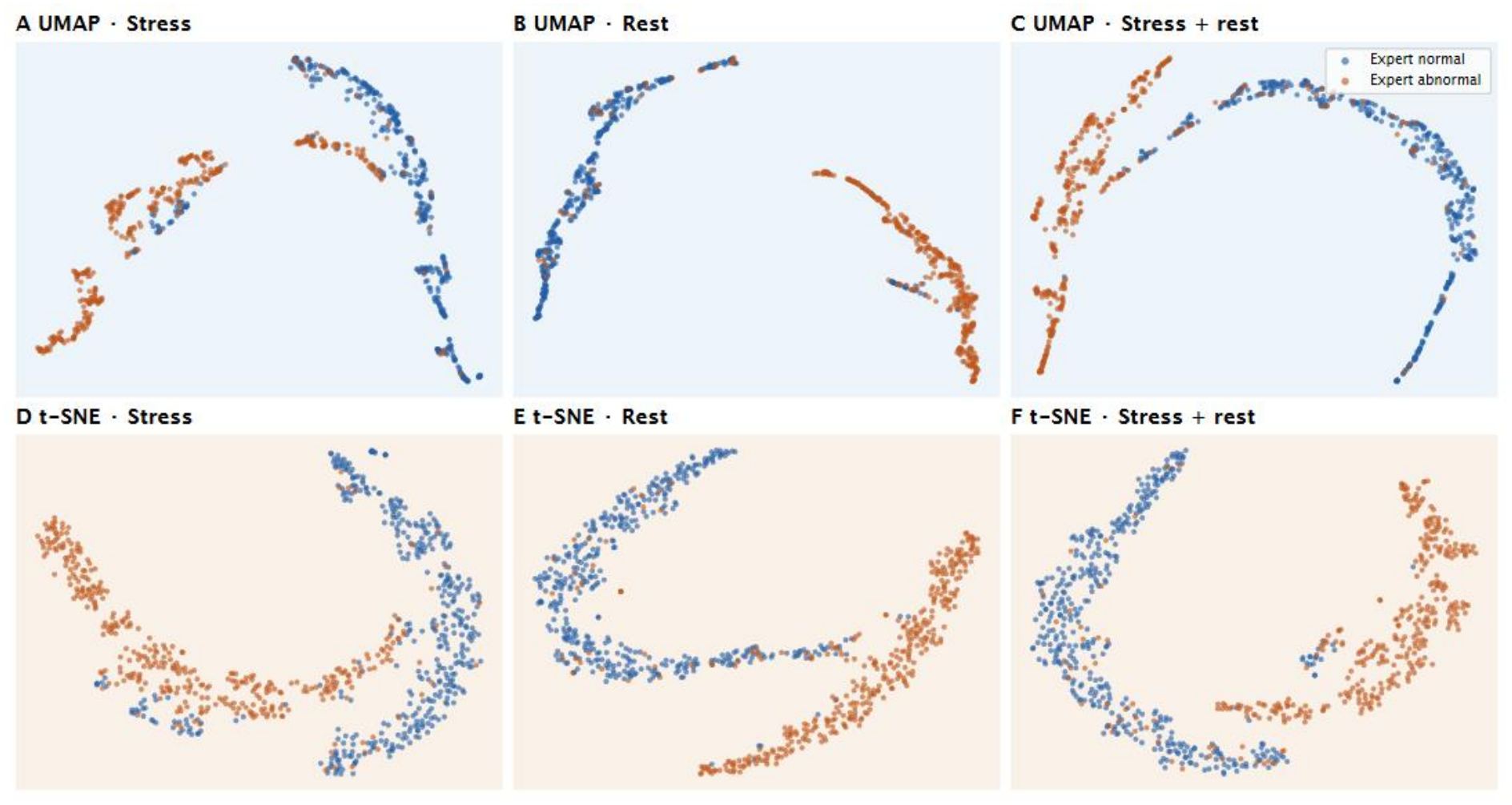
Held-out feature representations by acquisition phase. (A–C) UMAP for stress, rest, and combined inputs. (D–F) t-SNE in the same column order. Each point represents one of the 793 matched held-out patients. Labels colour the points after embedding. Each panel has independently fitted coordinates and arbitrary axes; the plots are descriptive.

### 3.5. Input and CPU footprint

The primary two-channel input comprised two 64 × 64 arrays (8,192 scalar values) representing the two half-arc means. The median source stress DICOM file size was 259 KiB. The saved classifier contained 27,665 parameters and occupied approximately 140 KiB. In the 100-file warm ARM64 Mac benchmark, median processing time was 3.3 ms per file (95th percentile, 3.8 ms). These measurements describe the projection classifier implementation; no equivalent runtime, peak-memory, or storage benchmark was performed for QPS or another polar-map workflow.

## 4. Discussion

This study evaluated a compact classifier that predicts expert-defined myocardial perfusion abnormality directly from unreconstructed stress SPECT projections. The reference label was derived from experts’ review of stress and rest polar maps with specialist confirmation, whereas the primary classifier received stress DICOM projections only. The model therefore predicts agreement with an integrated expert interpretation from an earlier representation in the imaging pipeline; it does not establish disease truth or replace expert interpretation. Unlike a reconstruction-and-polar-map inference pathway, the primary model does not need to reconstruct a volume, extract the myocardium, or generate a polar map at prediction time. The expert-derived reference nevertheless remains grounded in stress/rest polar-map review.

The use of stress projections alone at inference is the main workflow distinction of this study. It shows that the model can generate a patient-level prediction without requiring a rest-phase input, even though the source cohort underwent a two-day stress/rest protocol. This technical property should not be equated with a validated stress-only imaging strategy: the study did not prospectively select patients to omit rest imaging, and the classifier’s output was not used to determine whether a rest acquisition was performed. A possible future role would be as an adjunctive early signal within an established stress-first pathway, alongside standard clinical and imaging criteria. Such a role could be investigated for selected patients, but the present results do not support using the model alone to defer rest imaging.

The matched-phase experiment is particularly important for interpreting this potential. In 793 held-out patients, AUC was 0.895 for stress-only input, 0.910 for rest-only input, and 0.940 for combined stress-plus-rest input. The combined model improved AUC over stress alone by 0.045 (95% CI, 0.030–0.060; adjusted DeLong P = 1.56 × 10^-8), with a corresponding paired decision difference (McNemar P = 3.18 × 10^-8). Combined input also outperformed rest alone. These findings show that rest-phase input contributed measurable incremental discriminatory information in this matched held-out refit; it would not be accurate to describe the rest contribution as negligible. The internal combined-minus-stress difference was smaller and imprecise (0.009; 95% CI, -0.023 to 0.042; adjusted P = 1.00). Filename-based pairing and the unavailable clinical examination crosswalk also limit interpretation of the paired comparison. The phase results therefore support additional evaluation of stress-only inference, while indicating that the combined input performed better in the held-out matched cohort.

A clinically meaningful radiation benefit remains a hypothesis for future workflow testing, not an outcome of this study. If a stress-projection model were prospectively validated as one component of an established stress-first selection pathway, it might eventually help identify selected patients for whom a rest acquisition could be avoided. That would have the potential to reduce additional radiotracer administration and radiation exposure in those patients. We did not measure administered activities, the number of rest acquisitions avoided, cumulative dose, or downstream clinical outcomes, and we did not test the safety of a rest-omission decision. The model’s operating characteristics also matter: at the validation-selected cutoff, held-out sensitivity was 92.7%, whereas the exploratory higher-sensitivity cutoff increased sensitivity to 98.2% but reduced specificity to 42.8%. The exploratory cutoff was chosen after inspection of held-out results and cannot establish clinical triage safety[22, 23].

The practical contribution is a measured low-footprint implementation in one CPU environment. The primary input comprised two 64 × 64 half-arc means (8,192 scalar values), rather than the 131,072 values in the original 32-view stack. The classifier contained 27,665 parameters and occupied approximately 140 KiB; the median source stress DICOM file size was 259 KiB. Warm CPU processing had a median of 3.3 ms per file (95th percentile, 3.8 ms) on the tested ARM64 Mac configuration. These figures support feasibility of a small local inference pathway, but they should not be interpreted as measured reductions in total patient-exam storage or peak memory. Nor do they establish a speed or storage advantage over Cedars-Sinai QPS or other reconstruction-based quantitative workflows: we did not measure those workflows side by side. The benchmark included file reading and DICOM decoding but excluded model loading, network transfer, and clinical-system integration; file reads may have been served from cache. The exact CPU model and operating-system details were not retained, and benchmarking across multiple CPU classes, memory configurations, operating systems, and routine clinical workflows remains necessary. This use case aligns with work on optimizing inference in low-resource environments[49].

The two-channel model retained discrimination despite discarding within-half angular order. Its adjusted ROC-area advantage over the native-stack model was uncertain, and single fits cannot establish equivalent performance or stable model rankings. In the 699-patient reconstruction-available subset, the projection models achieved higher ROC areas than the separately fitted supplied-volume model. This comparison is conditional on reconstruction export availability and on an incompletely documented reconstruction pathway. The markedly lower ROC area in patients without supplied volumes also indicates that the comparison subset was not representative of the full held-out cohort.

Masking and tested dilations reduced discrimination. Boundary uncertainty, removed context, and multiplication after standardization could contribute. Specialist-created annotations provided a reference, but the segmentation test was small and annotation variability was unquantified. Attribution maps identify review candidates rather than established anatomical or causal explanations[46, 50, 51].

Several limitations constrain interpretation. All patients came from one hospital and underwent the same supine two-day technetium-99m stress/rest protocol. Exact recruitment dates, scanner make/model, and administered activities were unavailable, and acquisition metadata were incomplete. Demographic variables were not used as model inputs; age- or sex-stratified performance was not assessed. The higher held-out discrimination could reflect case mix or export procedures. The held-out cohort was from the same hospital, and clinical identity aliases could not be fully excluded. The source-folder and prepared-benchmark counts differ, and the exact record-level reasons for all differences were not retained. The expert reference details on scoring thresholds, blinding, disagreement resolution, and equivocal cases were also unavailable. We did not perform a direct QPS or polar-map workflow comparison for end-to-end time, peak memory, or storage. Independent coronary disease and clinical outcomes were not available, so performance reflects expert-label agreement rather than validated disease diagnosis.

Further evaluation should include independent institutions, repeated model training, scanner and protocol variation, hardware-specific inference benchmarks, and prospective reader/worklist studies. For a stress-first application, prospective evaluation should prespecify the patient-selection algorithm, evaluate false-negative risk and clinical outcomes, compare stress-only and stress/rest pathways, and directly quantify any avoided rest acquisitions and radiation exposure. Age and sex summaries and subgroup analyses should be reported if suitable source data become available. Before clinical deployment, workflow consequences, calibration across sites, and the effect on patient management require validation.

## 5. Conclusions

A compact two-channel classifier predicted expert-defined myocardial perfusion abnormality directly from unreconstructed stress SPECT projections, achieving an AUC of 0.970 in a same-centre held-out cohort and a median warm CPU processing time of 3.3 ms per stress DICOM file in one ARM64 configuration. The primary inference pathway avoids volume reconstruction and polar-map generation and uses a 27,665-parameter model with an approximately 140-KiB saved size. These findings support further evaluation of stress-projection classification as a low-footprint adjunct within a clinically governed stress-first workflow. The matched-phase analysis nevertheless showed higher discrimination with combined stress/rest input than with stress alone. This study did not establish the safety of omitting rest imaging, demonstrate clinical benefit, validate disease diagnosis, or measure radiation-dose reduction. Independent validation and prospective workflow evaluation are required.

## Data Availability

for data availability contact

## Ethics approval and consent to participate

The study was approved by the Ethics Committee of Shiraz University of Medical Sciences (IR.SUMS.MED.REC.1403.450). The requirement for informed consent was formally waived. The anonymized example scans were cleared for publication.

## Data availability

The data supporting this study are available from the corresponding author on reasonable request and subject to institutional and ethics requirements. The authors intend to make shareable data publicly available by publication; repository details will be added once a deposit has been established.

## Code availability

The preprocessing, model, evaluation, and figure-generation code is available from the corresponding author on reasonable request. The authors intend to make shareable code publicly available by publication; repository details will be added once a deposit has been established.

## CRediT authorship contribution statement

Fatemeh Kazemzadeh: Methodology, Investigation, Data curation, Writing – original draft. Mohammadmehdi Kazemzadeh: Methodology, Investigation, Data curation. Elham Ebrahimi: Validation, Software. Mehrzad Lotfi: Supervision. Farshid Gheysari: Supervision. Fatemeh Kazemzadeh and Mohammadmehdi Kazemzadeh contributed equally and share first authorship.

## Acknowledgements

The authors thank the clinicians, technologists, reception staff, and administrative personnel at Al-Zahra Cardiology Hospital, Shiraz, for their contributions to patient care, examination coordination, and data collection.

## Declaration of generative AI and AI-assisted technologies in the manuscript preparation process

During the preparation of this work, the authors used OpenAI ChatGPT and Codex to assist with drafting, language editing, and manuscript organization. The authors reviewed and edited the generated content, verified scientific statements and references against the saved analysis records and primary sources, and take full responsibility for the content of the publication.

